# Claims-based algorithms to identify non-arteritic anterior ischemic optic neuropathy: A validation study in the FDA Sentinel Real-World Evidence Data Enterprise (RWE-DE)

**DOI:** 10.64898/2026.12.09.26369972

**Authors:** Rishi J. Desai, Priyanka Anand, Haritha Pillai, Joyce Lii, Po-Yin Chang, Fatma M. Shebl, Sarah K. Dutcher, Gerald J. Dal Pan, Robert Ball, Yandong Qiang, Wei Hua, Rhea Lloyd, Meighan Rogers Driscoll, Ryan Schoeplein, Sengwee Toh, Tais Estrela, J. Tatiana Hathaway, Yasaman Anvarinia, Sebastian Schneeweiss, Joseph F. Rizzo

## Abstract

**Introduction:** Non-arteritic anterior ischemic optic neuropathy (NAION) is a rare cause of sudden, painless vision loss due to optic neuropathy, mostly in middle- and older-aged adults. There is no specific diagnostic code for NAION, and there is limited validation of claims-based outcome definitions commonly used in drug safety investigations.

**Methods:** We conducted a primary validation study within the Mass General Brigham (MGB) data asset of the FDA Sentinel Real-World Evidence Data Enterprise (RWE-DE), linking Medicare and Medicaid claims to electronic health records (EHRs). Adults with an incident ischemic optic neuropathy (ION) diagnosis code (ICD-10-CM: H47.01x) between 2016–2020 and ≥180 days prior insurance enrollment were identified and stratified by baseline type 2 diabetes mellitus (T2DM) status. Ophthalmologists classified true positive cases based on detailed chart review using standardized criteria. We estimated positive predictive values (PPVs) for 20 nested claims-based algorithms that sequentially improved specificity by accounting for other causes. A secondary validation study evaluated selected algorithms in the RWE-DE Commercial Network’s HealthVerity data asset.

**Results:** Of 1,989 potential cases with an ION diagnosis code, 266 met inclusion criteria and 200 were sampled for adjudication in the primary study. Of the 200 cases identified using a single ION code, 28 (14%) had insufficient data required for manual validation, leaving 172 for analysis, of which 113 cases were confirmed to have NAION yielding a PPV of 0.66 (95% CI: 0.58-0.73). The highest-performing algorithm combining a specialist visit and excluding vasculitis and optic atrophy achieved a PPV of 0.85 (95% CI: 0.55-0.98) in T2DM patients and 0.71 (95% CI: 0.48-0.89) in non-T2DM patients. The HealthVerity sample included limited EHR documentation, precluding reliable PPV estimation.

**Conclusions:** More than one third of all cases identified using a single ICD-10-CM code were not true NAION cases. Incorporating specialist visits and excluding alternative etiology led to algorithms with moderate-to-high PPV.

**Key points:** This article describes a validation study conducted within the U.S. FDA’s Sentinel Real-World Evidence Data Enterprise to evaluate the performance of claims-based algorithms for identifying non-arteritic anterior ischemic optic neuropathy (NAION). We further describe the implications of these findings for the selection of claims-based outcome definitions in future comparative safety studies and the interpretation of existing literature.

## I. Introduction

Non-arteritic anterior ischemic optic neuropathy (NAION) is characterized by sudden, painless vision loss due to optic neuropathy which typically occurs in middle- and older-aged adults. The clinical presentation of NAION may sometimes resemble other pathologies.^1^ On a population level, NAION incidence is rare and is reported to be in the range of 3-5 cases per 100,000 person-years; with higher incidence among older adults and those with cardiometabolic risk factors including hypertension and diabetes.^2^

NAION has been identified as a suspected adverse event related to certain medications such as phosphodiesterase-5 inhibitors (PDE5i), and more recently glucagon-like peptide 1 receptor agonists (GLP-1 RA).^3,4^ In drug safety investigations, administrative claims data from insurers are routinely used to evaluate the risks of health outcomes because they reflect clinical practice, include a variety of patient groups often under-represented in clinical trials, offer large sample sizes and long-term follow-up, and can identify serious outcomes that prompt patients to seek clinical care.^5^ However, claims data capture limited clinical detail which raises concerns about the extent to which clinically complex study endpoints such as NAION can be identified reliably. Measurement characteristics such as sensitivity, specificity, and positive predictive value (PPV) of the outcome are important quality markers for epidemiologic studies.^6^ It is well documented that high specificity is desirable in outcome definitions as it will lead to unbiased relative risk (RR) estimates even when sensitivity is imperfect.^7^ Once a sufficiently high PPV or specificity is demonstrated in a validation study, it informs the degree of outcome misclassification and facilitates the interpretation of results when adjudication of every single endpoint in a claims data analysis is unavailable or infeasible.^8^ Establishing the measurement characteristics of a claims-based NAION algorithm is thus of great importance for the interpretation of medication safety studies. In support of an ongoing regulatory inquiry in the FDA Sentinel System investigating the risk of NAION following GLP-1 RA use, we conducted a validation study evaluating the performance of various algorithms to identify NAION from claims data, using review of clinical notes by a team of four ophthalmologists as the gold standard. Three of our ophthalmologists were also neuro-ophthalmologists, who are the subspecialists that are most aligned with the diagnosis of NAION.

## II. Methods

### Data source

The primary validation study was conducted using FDA Sentinel Real-World Evidence Data Enterprise (RWE-DE) Development Network’s Mass General Brigham (MGB) data asset.^9^ Briefly, electronic health records (EHRs) from the MGB health system in the Boston metropolitan area including two academic hospitals, three specialty hospitals, seven community hospitals, home care services, and a robust network of specialty practices, urgent care facilities, and outpatient clinics/surgical centers, linked with national Medicaid and Medicare claims data spanning January 2007 through December 2020, were available as part of the RWE-DE to support FDA Sentinel System analyses. All data recorded in the EHRs, including free-text reports, were available for this validation study.

To evaluate the algorithms defined and validated at MGB, we conducted a second, confirmatory validation study of NAION diagnoses using the FDA Sentinel RWE-DE Commercial Network’s HealthVerity data asset. This resource comprises closed medical and pharmacy claims data from a large, national commercial insurance database linked to three EHR sources spanning January 2018 through June 2024. The EHR sources include data from primary and specialty care ambulatory practices. Clinical notes were available for a subset of patients with an ION diagnosis code during the years 2022 through 2024 for this validation study.

### Base cohort

Our base study cohort included patients aged 18 years and older (Medicaid) or 65 years and older (Medicare) who had at least one International Classification of Diseases, Tenth Revision, Clinical Modification (ICD-10-CM) diagnosis code for “ischemic optic neuropathy” (ION: H47.01; H47.011; H47.012; H47.013; H47.019) recorded in their claims data between January 1, 2016, and December 31, 2020. As they cover a broad category of ischemic optic neuropathy, these ION codes are the most relevant codes to identify NAION with high sensitivity, but these codes are relatively non-specific because they may include ION due to other conditions. The first recorded ION code was the index date, with the 180-day period of continuous insurance enrollment preceding it defined as the baseline period. Considering the FDA Sentinel System analysis that is supported by this validation study is focused on patients with an underlying diagnosis of type 2 diabetes mellitus (T2DM), we stratified the cohort by baseline T2DM status and reported all analyses with this stratification to understand performance characteristics of NAION algorithms by T2DM status.

### Inclusion and exclusion criteria

From those patients identified in the base cohort, we excluded patients with metastatic cancer, benign or malignant tumor of the eye, orbit or brain, or stem cell transplant recorded in their claims during the baseline period. We implemented a ‘system-use criterion,’ requiring that each patient’s claims-based ION diagnosis be matched to an ION diagnosis within ±30 days in the MGB EHR administrative records, thereby confirming that the encounter generating the claims code occurred within the MGB health system. This was implemented to ensure that the claims code that marked an encounter as a potential case in the claims data stream was generated by an encounter in the MGB system, thereby allowing the respective clinical information in the EHR to be reviewed by our medical experts. For the patients who were excluded from the study due to the application of the system use criterion, the diagnosis code found in the claims data set was likely generated by another provider operating outside the MGB EHR system. For those external encounters, our medical experts would not have available clinical notes to review to verify or refute the diagnosis of NAION.

### Sample size considerations

Given the available resources and time, we predefined 200 cases as our target sample size for adjudication in the primary validation study. We calculated estimated precision of the PPV based on varying sample sizes and noted that the precision remained relatively stable with more than 100 cases (for a PPV of 0.8: lower 95% confidence interval (CI)= 0.71 at a sample size of 100 and lower 95% CI= 0.74 at a sample size of 200, **Appendix Figure 1**).

### Claims-based algorithms for NAION

We defined a series of nested algorithms with increasing specificity to define NAION using claims data (**Figure 1**). The least specific definition, algorithm 1, included a new ION diagnosis code (ICD-10-CM: H47.01; H47.011; H47.012; H47.013; H47.019) in either inpatient or outpatient setting to mimic the definition used by some prior safety studies.^10-14^ We then defined algorithm 2 to additionally exclude cases with history of anti-neutrophilic cytoplasmic autoantibody and other causes of vasculitis within 180 days before and 2 weeks after the index event to potentially exclude arteritic causes of anterior ischemic optic neuropathy, which can clinically present similar to NAION. Algorithm 3 further excluded cases where diagnosis codes for optic atrophy were recorded within 180 days before and including the index event to rule out a distinct, established cause of vision loss that could have been the result of a wide range of disorders. Algorithm 4 further excluded conditions that could be misdiagnosed as NAION including multiple sclerosis, optic neuritis, and other conditions within 180 days before and 2 weeks after the index event. Finally, algorithm 5 excluded cases with recent ocular surgery (cataract or LASIK +/-30 days) to reduce the possibility that the ION code reflected a surgical complication rather than idiopathic NAION, recognizing that this may exclude some true NAION cases occurring in a post-surgical context. The detailed list of all codes used in various algorithms are provided in **Appendix Table 1**.

**Figure 1:**
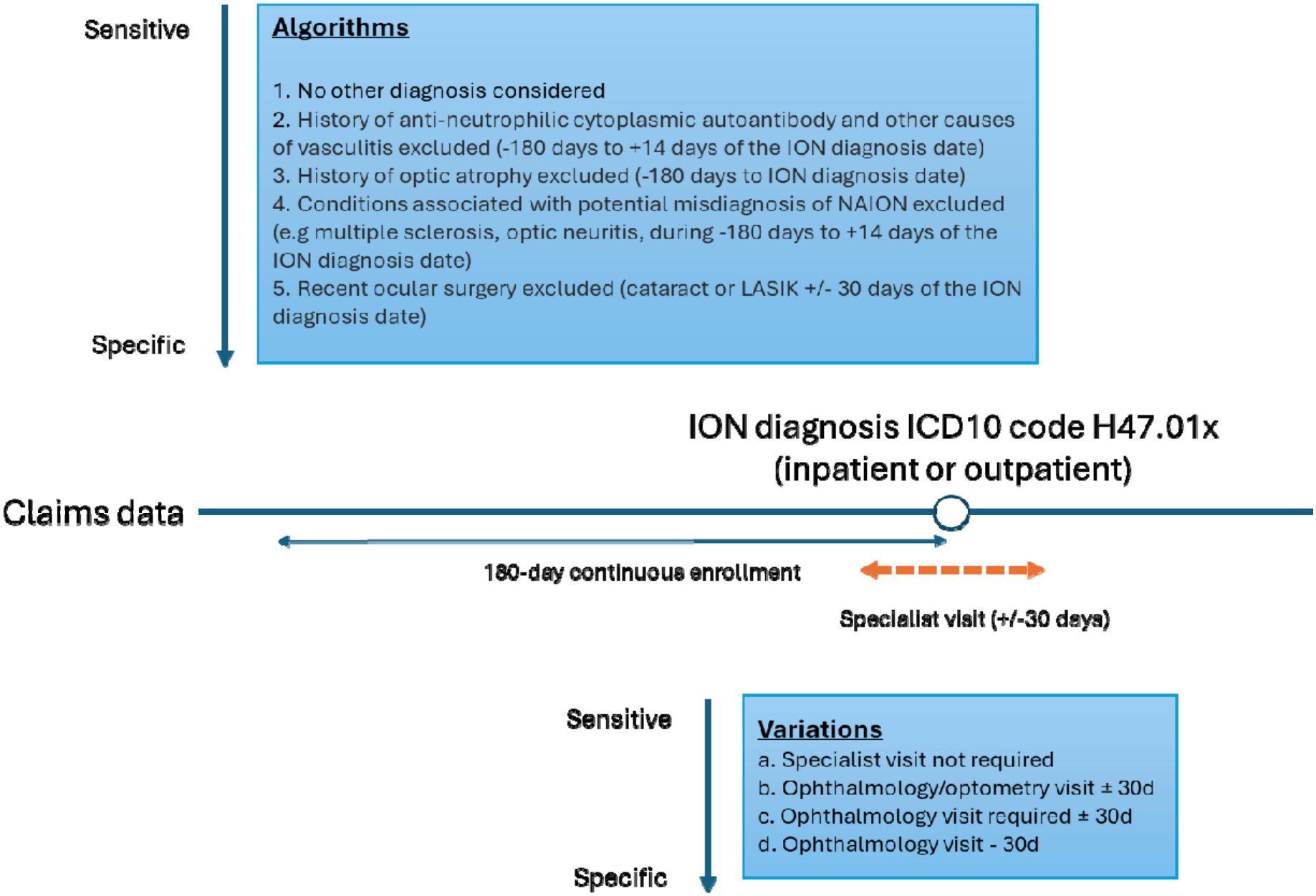
Candidate algorithms to define non-arteritic anterior ischemic optic neuropathy (NAION) in administrative claims data.

All five algorithms were implemented with four variations: a) no requirement of a specialist visit around the index date, b) required ophthalmologist OR optometrist visit in ± 30 days of the index date, c) required ophthalmologist visit in ± 30 days, and d) required ophthalmologist visit in -30 days of the index date to ensure the diagnosis code appears after a specialist consult. The ±30-day window was selected based on clinical judgment reflecting typical care-seeking patterns for acute vision loss.

### Expert determination of reference standard NAION case determination

Among patients identified by the broadest claims-based algorithm (algorithm 1), our clinicians reviewed medical charts for the target sample size of 200 patients. Information recorded as structured data or free text in MGB EHRs during hospital stays and outpatient medical visits including discharge summaries, progress notes, laboratory test results and inpatient pharmacy dispensations were available to our reviewers. Additionally, results from tests that were conducted outside of MGB and reported by other providers were also available. The review team included four board-certified ophthalmologists, three of whom had subspeciality training in neuro-ophthalmology. The expert assessment criteria were assembled based on key articles and guidelines from professional societies and are outlined in **Appendix Table 2 and 3**.^1,15^ Based on the criteria, the reviewers provided a five-category assessment: “Highly Likely NAION”, “Likely NAION”, “Ruled Out NAION”, “Unlikely NAION”, and “Insufficient Data to Make a Determination”. Native EPIC interface was used for the MGB chart review; while charts from HealthVerity were processed using the CORA (Clinical Optimized Record Annotation) tool, which is an efficient annotation graphical user interface (GUI) with customized keywords highlighted with natural language processing during the manual review of patient charts.^16^

### Statistical analysis

To establish interrater reliability across the four reviewers, a common set of 30 cases was reviewed by all reviewers. Agreement was evaluated using kappa statistics calculated for all pairwise combinations of reviewers. Following confirmation of high interrater agreement (kappa of 0.90 across the four reviewers), the remaining cases were assigned randomly for independent reviews by the medical team.

Descriptive statistics for patient demographics were reported for the validation study. Further, we summarized demographics for patients who were excluded from the validation study sample due to the system use criteria described above. To assess the performance of the 20 claims-based algorithms (5 algorithms * 4 variations. **Figure 1**), we computed PPVs as the number of patients identified as having NAION based on the expert review (the true positives) divided by the number of those identified as having NAION by the claims-based algorithm (the total positives) and provided 95% exact binomial confidence intervals. To mark a true positive case, we collapsed “Highly Likely NAION” or “Likely NAION” into “NAION Present” and collapsed “Ruled Out NAION” or “Not NAION” into “NAION Absent”. Patient records that were marked as “Insufficient Data” by our experts were removed from the analysis as their true case status remained unknown.

## III. Results

### Primary study sample from MGB

We first identified 1,989 individuals (660 patients with T2DM and 1,329 without T2DM) who met algorithm 1 criteria with a new claims-based diagnosis of ION after at least 6 months of continuous enrollment between 2016 and 2020 (**Figure 2**). A total of 266 patients met all inclusion criteria. To meet the target sample size of 200, we retained all 70 eligible patients with T2DM and randomly sampled 130 of the remaining 196 non-T2DM eligible patients.

**Figure 2:**
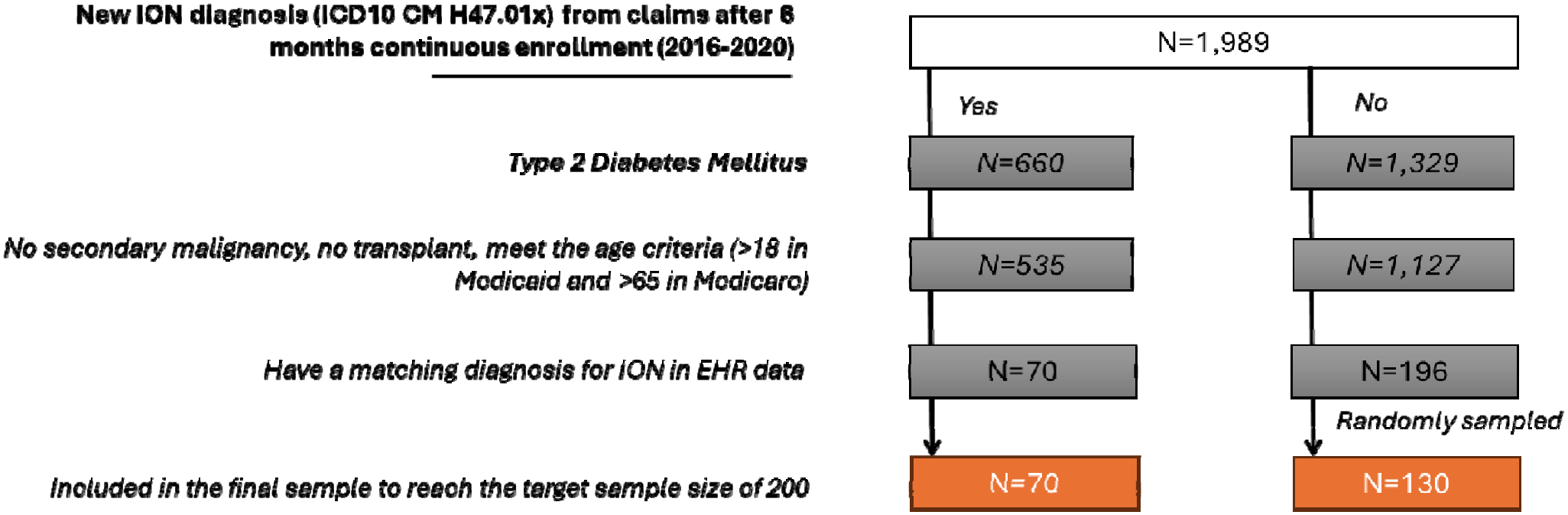
Primary validation study sample assembly, Mass General Brigham data asset, 2016-2020.

**Table 1** presents baseline characteristics of the validation study sample (n=200), overall and stratified by T2DM status. In the validation sample, the mean (SD) age was 74.6 (8.4) years overall, 75.1 (8.7) years among individuals with T2DM (n=70), and 74.3 (8.2) years among those without T2DM (n=130). The sex distribution was differed somewhat across strata, with males comprising 64.3% in the T2DM group and 47.7% in the non-T2DM group. Most participants were white (89.5% overall; 85.7% with T2DM and 91.5% without T2DM). Calendar year of cohort entry was relatively evenly distributed from 2016 through 2019, with 10.5% entering in 2020. Among the 1,396 potential cases excluded due to the system-use inclusion criteria, the mean (SD) age was slightly higher at 78.4 (10.1) years overall.

**Table 1:** Patient characteristics of the primary validation study sample, Mass General Brigham data asset, 2016-2020.

| **Patient characteristics** | **All patients** | **Type 2 diabetes mellitus (T2DM)** | **Non-T2DM** |
|---|---|---|---|
| **N** | 200 | 70 | 130 |
| **Age, mean (SD)** | 74.6 (8.4) | 75.1 (8.7) | 74.3 (8.2) |
| **Sex** |  |  |  |
| **Male** | 107 (53.5) | 45 (64.3) | 62 (47.7) |
| **Race** |  |  |  |
| **White** | 179 (89.5) | 60 (85.7) | 119 (91.5) |
| **Calendar year of cohort entry** |  |  |  |
| **2016** | 41 (20.5) | 13 (18.6) | 28 (21.5) |
| **2017** | 53 (26.5) | 22 (31.4) | 31 (23.8) |
| **2018** | 37 (18.5) | <11<sup>a</sup> | <11<sup>a</sup> |
| **2019** | 48 (24.0) | 20 (28.6) | 28 (21.5) |
| **2020** | 21 (10.5) | <11<sup>a</sup> | <11<sup>a</sup> |
| **Ophthalmologist visit** | 36 (18.0) | 12 (17.1) | 24 (18.5) |
| **Cardiovascular disease** | 14 (7.0) | <11<sup>a</sup> | <11<sup>a</sup> |
| **Giant cell arteritis (baseline + 14 days)** | 11 (5.5) | <11<sup>a</sup> | <11<sup>a</sup> |
| **Number of ambulatory visits, mean (SD)** | 17.0 (13.9) | 18.7 (17.1) | 16.1 (11.7) |
| **Number of inpatient/hospital visits, mean (SD)** | 0.4 (0.9) | 0.4 (0.8) | 0.4 (0.9) |
| **Number of other ambulatory visits, mean (SD)** | 1.9 (3.8) | 1.5 (2.3) | 2.0 (4.3) |
| **Number of filled prescriptions, mean (SD)** | 20.0 (15.8) | 24.7 (16.4) | 17.4 (14.9) |
| **Number of generics dispensed, mean (SD)** | 8.6 (5.2) | 10.1 (5.3) | 7.8 (5.0) |

<sup>a</sup> Data are not presented in these cells due to a small sample size or to assure a small cell cannot be recalculated through the cells presented.

### Algorithm performance in the primary study sample from MGB

Out of the 200 cases manually reviewed, the experts marked 28 cases (14%) as having insufficient evidence to determine the true case status. After excluding those, a total of 172 cases contributed to calculation of PPVs for the claims-based algorithm. **Figure 3** displays the PPV and 95% CIs for all claims-based algorithms we defined to identify NAION, stratified by T2DM status. In the T2DM group, PPVs ranged from approximately 0.71 to 0.85. Notably, Algorithm 3b (ION code plus specialist visit ±30 days and excluding vasculitis/atrophy) yielded the highest point estimate (0.85; 95% CI: 0.55–0.98). In the non-T2DM group, the performance was comparatively lower with PPVs ranging from approximately 0.45 to 0.71, with narrower CIs for less restrictive algorithms and wider CIs for more restrictive ones, reflecting smaller sample sizes.

**Figure 3:**
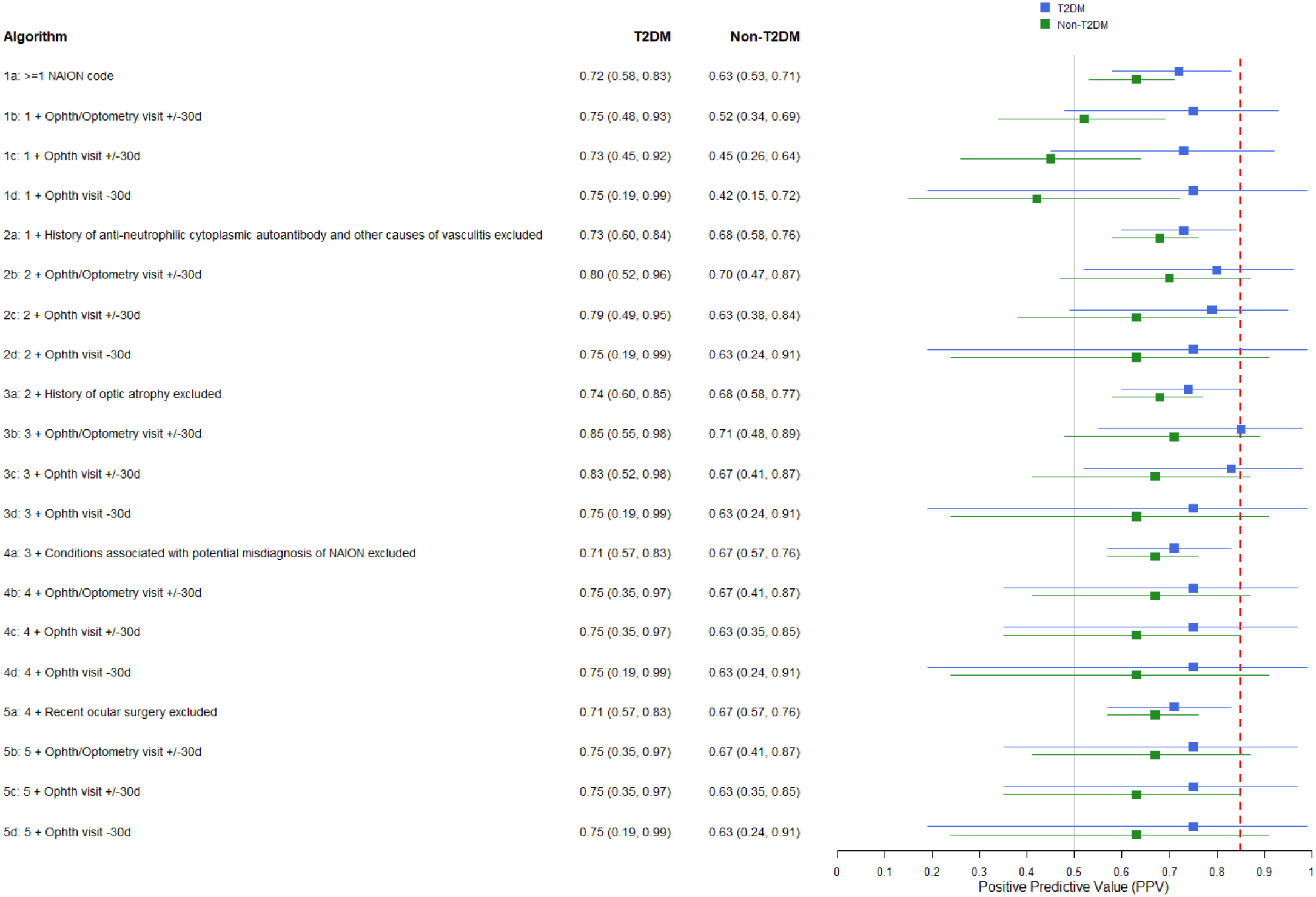
Positive predicted values (PPVs) and 95% confidence intervals (CIs) for against expert review. Footnote: The red dotted line shows point estimate of the best performing algorithm (3b)

Among the EHR-confirmed non-NAION cases (i.e., false positives for claims-based algorithm), giant cell arteritis (11.5%) and optic neuritis (3.4%) were more common compared to true positive EHR-confirmed cases (<1% for both). Among 113 EHR-confirmed cases, 26 cases (23%) were marked as prevalent during the manual review based on information recorded in historical EHRs but appeared as incident events in claims data due to insufficient history.

### Secondary study sample from HealthVerity

As the secondary study was initiated following the primary, we limited this validation study to algorithms that demonstrated a robust performance in the primary sample. Specifically, we first identified 2,827 patients meeting the algorithm 2b for NAION in the claims data. Of those, we included 242 cases who had clinical notes from ophthalmology visits available for review.

### Algorithm performance from the secondary study sample from HealthVerity

Among the 242 potential NAION cases included, more than half (137, 57%) had insufficient information related to NAION or competing diagnoses to make a final determination. Specifically, these cases did not include confirmatory notes from specialists as well as ophthalmologic examination findings to manually assess the validity of the coded NAION. Even among the remaining 43% cases for which final determinations were made, the annotators found it challenging to draw conclusions given suboptimal quality of notes and lack of essential diagnostic information for NAION including visual field tests and optical coherence tomography. **Appendix Table 4** shows select annotator comments that describe their key challenges in making conclusions. Considering this substantial limitation, we determined that calculating and reporting performance characteristics of the claims-based algorithms was infeasible in this sample due to uncertain validity of the reference standard NAION diagnosis.

## IV. Discussion

In this validation study of claims-based NAION algorithms, we observed that the performance of a single ICD-10-CM ION diagnosis code (algorithm 1) without additional restrictions was suboptimal to identify NAION. Requiring a specialist encounter (i.e., an ophthalmology or optometry visit) within ±30 days of the ION code improved the PPV, and further excluding patients with the most common alternative causes of vision loss—vasculitis and optic atrophy—based on claims diagnoses yielded additional improvement in performance.

We take this opportunity to highlight some core challenges in defining a clinically complex safety outcome such as NAION using claims data. A sensitive definition, such as our algorithm 1 that uses only one diagnosis code for ION, has been used in some prior studies.^10-14^ However, algorithm 1 was found to have low performance in our validation study. When used alone without adjudicating identified potential cases, it could introduce substantial bias in pharmacoepidemiology studies due to outcome misclassification, especially for rare outcomes such as NAION, and nondifferential misclassification of outcomes under even minor departures from perfect specificity could lead to a downward bias and result in underestimation of risk.^17^ If the misclassification is differential, due to differential surveillance for NAION in different exposure groups, then the bias will be somewhat unpredictable. Comparative safety studies reliant on administrative claims data to identify NAION should explicitly acknowledge and address the potential bias in their study due to outcome misclassification.

A prior validation study by Hamedani et al.^18^ that used a single diagnosis code recorded in EHRs from 3 academic medical centers (University of Pennsylvania, University of Michigan, and Stanford University) to identify NAION events using a similar approach to our algorithm 1 reported an overall PPV of 0.75, which is somewhat higher than our findings (0.62 for non-T2DM and 0.72 for T2DM patients). Some differences between our study and Hamedani et al. are notable. First, we have defined NAION using administrative claims data, a key data source used for drug safety investigations, rather than using structured EHR data used in the prior Hamedani et al. investigation. Second, PPV is a function of prevalence, so the results may reflect prevalence differences in NAION between the population examined by Hamedani et al. and our study. Further, we outline various enhancements in the algorithm by considering alternative causes and diagnostic conditions that could lead to inaccurate recording of NAION. Future safety studies could benefit from using a more specific claims-based definition that demonstrated improved performance in our study.

Beyond its direct clinical and methodological implications, this study also informs future comparative safety analyses and carries relevance for assessment of current literature. Our approach of sequentially refining the algorithm, incorporating requirements for specialist encounters and exclusions for common alternative diagnoses on top of a single diagnosis code, improved PPV substantially (0.71-0.85 in T2DM, 0.45-0.71 in non-T2DM).These results reinforce that claims-based ascertainment of a clinically complex outcome such as NAION requires careful algorithmic specification, and that the measurement properties of the chosen definition carry meaningful implications for the internal validity of descriptive studies of NAION incidence as well as comparative pharmacoepidemiologic safety analyses.

This validation study was conducted consistent with the FDA’s 2024 guidance on Real-World Data: Assessing Electronic Health Records and Medical Claims Data to Support Regulatory Decision-Making for Drug and Biological Products, which recommends using standardized medical record review processes, including the use of standardized tools, documentation of process, and training of personnel. However, there are still some important limitations to this study that deserve discussion. First, in our confirmatory validation study, we were not able to evaluate the performance of the algorithms in HealthVerity, because of poor availability of granular, clinical data required for NAION adjudication. Second, claims data inherently suffer from left truncation because of incomplete history of patients prior to their insurance enrollment. This could lead to bias in treatment effect estimation due to inclusion of prevalent cases in a safety study focused on incident events. We recommend using all available historic information from claims data to exclude prevalent NAION in future safety investigations that are focused on identifying incident events to minimize this bias. Third, the precision of our estimates was limited for some of our more restrictive algorithms. Quantitative bias analyses for outcome misclassification based on these estimates should therefore account for this statistical uncertainty by modeling a range of possible values. Fourth, the performance of an algorithm may vary by various factors, such as data source, study population, study time frame, and exposure status. These factors should be considered when applying these algorithms in different study scenarios. Finally, we did not have a true-negative sampling arm to enable specificity estimation and only provided PPV estimates. We also acknowledge that 14% of our sample did not have sufficient confirmatory data available and therefore was excluded from PPV calculations; this exclusion makes an inherent assumption that availability of sufficient clinical information is not correlated with the true NAION status. If this assumption is violated, our PPV may be systematically under- or over-estimating the performance of various algorithms.

In conclusion, we provided robust information regarding validity of claims-based algorithms to identify NAION. This information provides important context for interpreting existing pharmacoepidemiologic investigations and will guide outcome definitions and quantitative bias analysis for future studies.

## Data Availability

Our data use agreements prohibit sharing of source data and data derivatives with non-covered individuals and organizations. However, Medicare and Medicaid data may be requested through ResDAC: https://resdac.org/.

## V. Disclaimers

This project was supported by Task Order 75F40124F19014 under Master Agreement 75F40119D10037 from the U.S. Food and Drug Administration (FDA). FDA coauthors reviewed the study protocol, statistical analysis plan, and the manuscript for scientific accuracy and clarity of presentation. Representatives of the FDA reviewed a draft of the manuscript for presence of confidential information and accuracy regarding statement of any FDA policy. The views expressed are those of the authors and do not necessarily represent the official views of, nor an endorsement by, the U.S. FDA, Department of Health and Human Services, or the U.S. Government. M.R.D, R.S., and S.T. are employees of Harvard Pilgrim Health Care Institute, a non-profit organization that conducts work for government and private organizations, including pharmaceutical companies.

