## Supplemental file for "Claims-based algorithms to identify non-arteritic anterior ischemic optic neuropathy: A validation study in the FDA Sentinel Real-World Evidence Data Enterprise (RWE-DE)"

*Correspondence: rdesai@bwh.harvard.edu

**Appendix Figure 1**: Estimated precision by study size at different levels of positive predicted values
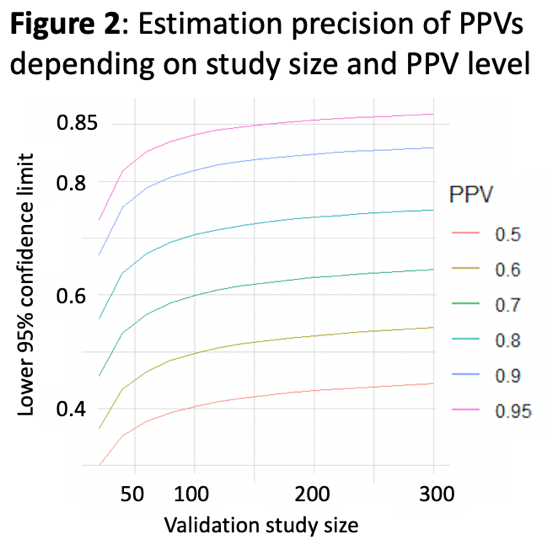

**Appendix Table 1: Definitions of the proposed claims-based algorithms, Algorithms 1 through Algorithm 5**

| **Name** | **Description** | **Coding** |
| --- | --- | --- |
| Algorithm 1 | One in- or out-patient code for NAION (=index event) | ICD-10-CM codes for ischemic optic neuropathy: H47.01; H47.011; H47.012; H47.013; H47.019 |
| Algorithm 1b | Algorithm 1 AND ophthalmologist OR optometrist visit in +/- 30 days |  |
| Algorithm 1c | Algorithm 1 AND ophthalmologist visit in +/- 30 days |  |
| Algorithm 1d | Algorithm 1c AND one in- or out-patient code for NAION within 0 to 30 days after the ophthalmologist visit |  |
| Algorithm 2 | Algorithm 1 AND NOT history of anti-neutrophilic cytoplasmic autoantibody and other causes of vasculitis | ICD-10-CM codes for the following conditions within 180 days before and 2 weeks after the index event:   - Giant cell arteritis: ICD-10 Diagnosis: M31.5, M31.6 - Granulomatosis with polyangiitis (GPA) / Wegener’s granulomatosis: ICD-10 Diagnosis: M31.3x - Microscopic polyangiitis (MPA): ICD-10 Diagnosis: M31.7 - Eosinophilic granulomatosis with polyangiitis (EGPA): ICD-10 DIAGNOSIS: M31.7 - Behçet’s disease: ICD-10 Diagnosis: M35.2 - Urticarial vasculitis: ICD-10 Diagnosis: L95.x (Vasculitis limited to skin, not elsewhere classified) - Kawasaki disease: ICD-10 Diagnosis: M30.3 - Central nervous system vasculitis: ICD-10 Diagnosis: I67.7, I68.2 - Rheumatoid vasculitis: ICD-10 Diagnosis: M02.2xx - Polyarteritis nodosa: ICD-10 Diagnosis: M30.0 - Takayasu arteritis: ICD-10 Diagnosis: M31.4 - IgA vasculitis (Henoch-Schönlein purpura): ICD-10 Diagnosis: D69.0 |
| Algorithm 2b | Algorithm 2 AND ophthalmologist OR optometrist visit in +/- 30 days |  |
| Algorithm 2c | Algorithm 2 AND ophthalmologist visit in +/- 30 days |  |
| Algorithm 2d | Algorithm 2c AND one in- or out-patient code for NAION within 0 to 30 days after the ophthalmologist visit |  |
| Algorithm 3 | Algorithm 2 AND NOT optic atrophy | ICD-10-CM codes for the following conditions within 180 days before and including the index event:   - Optic atrophy: ICD-10 Diagnosis: H47.2x |
| Algorithm 3b | Algorithm 3 AND ophthalmologist OR optometrist visit in +/- 30 days |  |
| Algorithm 3c | Algorithm 3 AND ophthalmologist visit in +/- 30 days |  |
| Algorithm 3d | Algorithm 3c AND one in- or out-patient code for NAION within 0 to 30 days after the ophthalmologist visit |  |
| Algorithm 4 | Algorithm 3 AND NOT conditions associated with potential misdiagnosis of NAION | ICD-10-CM codes for the following conditions within 180 days before and 2 weeks after the index event:   - Multiple sclerosis: ICD-10 Diagnosis: G35 - Neuromyelitis optica / Devic disease: ICD-10 Diagnosis: G36.0 - Other demyelinating diseases: ICD-10 Diagnosis: G36.x (except G36.0), G37.x - Optic neuritis: ICD-10 Diagnosis: H46.x - Papilledema or pseudo papilledema: ICD-10 Diagnosis: H47.1x, H47.33x - Central (CRVO) or branch retinal vein occlusion: ICD-10 Diagnosis: H34.81x, H34.83x - Central (CRAO) or branch retinal artery occlusion: ICD-10 Diagnosis: H34.1x, H34.2x - Systemic shock: ICD-10 Diagnosis: A48.3, O03.31, O04.81, O07.31, O08.1, O75.1, R57.x, R65.21, T78.2x, T79.4x, T81.1x, T88.2x - Drusen of optic disc: ICD-10 Diagnosis: H47.32x - Optic neuropathies: ICD-10 Diagnosis: H46.2, H46.3 - Syphilis: ICD-10 Diagnosis: A50.x, A51.x, A52.x, A53.x, A65, O98.1x - Uveitis: ICD-10 Diagnosis: H44.11x, H44.13x - Other disorders of optic disc: ICD-10 Diagnosis: H47.31x, H47.39x - Optic nerve sheath hemorrhage, hypoplasia, and other disorders: ICD-10 Diagnosis: H47.02x, H47.03x, H47.09x - Disorders of optic chiasm, visual pathways, visual cortex, or optic nerve injury and disorders: ICD-10 Diagnosis: H47.31x, H47.4x, H47.5x, H47.6x, H47.9 |
| Algorithm 4b | Algorithm 4 AND ophthalmologist OR optometrist visit in +/- 30 days |  |
| Algorithm 4c | Algorithm 4 AND ophthalmologist visit in +/- 30 days |  |
| Algorithm 4d | Algorithm 4c AND one in- or out-patient code for NAION within 0 to 30 days after the ophthalmologist visit |  |
| Algorithm 5 | Algorithm 4 AND NOT Cataract surgery or LASIK | CPT/HCPCS codes for the following procedures within 30 days before and including the index event:   - CPT/HCPCS codes:   0671T, 2020F, 3073F, 66830, 66982, 66983, 66984, 66987, 66988, 66989, 66991, G8627, G8628, G9389, G9390, G9391, G9392, S0800 |
| Algorithm 5b | Algorithm 5 AND ophthalmologist OR optometrist visit in +/- 30 days |  |
| Algorithm 5c | Algorithm 5 AND ophthalmologist visit in +/- 30 days |  |
| Algorithm 5d | Algorithm 5c AND one in- or out-patient code for NAION within 0 to 30 days after the ophthalmologist visit |  |

**Appendix Table 2: Criteria to determine rule out NAION diagnosis in medical records**

| **DECISION** | **CRITERIA** | **ITEMS** |
| --- | --- | --- |
| **Ruled out NAION** | NAION is ruled out if 1 or more of the following criteria are met: |  |
|  | Any intracranial tumor or metastatic tumor |  |
|  | Competing / alternative diagnosis is made or suspected in any medical entry during 60 days from an initial diagnosis of ischemic optic neuropathy (ION) | E.g., Central (CRVO) or branch retinal vein occlusion, CRAO etc. |
|  | Possible optic neuritis | Select "Possible" if the following 2 criteria are met:   - Note from an ophthalmologist or neurologist (MD or DO) indicating patient has optic neuritis - Patient reports of pain in the eye with visual loss   Supportive of neuritis but not required:   - Magnetic resonance imaging (MRI) evidence of enhancement of the involved optic nerve during +/- 60 days from ION diagnosis - Diagnosis of multiple sclerosis (MS), neuromyelitis optica (NMO) or myelin oligodendrocyte glycoprotein antibody disease (MOGAD) |
|  | Arteritic ION | Select "Arteritic" if ≥1 of the following are present +/- 30 days from ION diagnosis:   - Physician note suggesting a diagnosis of arteritis; with or without oral/intravenous steroids - Positive Temporal artery biopsy or ultrasound - Elevated ESR > twice upper limit of age/sex-adjusted normal and/or CRP ≥ 15 mg/L; w/ or w/out oral/iv steroids - History of jaw claudication, polymyalgia rheumatica, headache; w/ or w/out oral/iv steroids - Visual acuity, i.e. no light perception |
|  | ION secondary to other factors | Select “secondary” if ≥1 of the following:   - Marked systemic hypotension or significant anemia, including in relation to spine, vascular or cardiac surgery in 30 days prior to vision loss - Medication: for erectile dysfunction (PDE5i); amiodarone |
|  | Infections linked to symptoms resembling ION | Syphilis |

**Appendix Table 3: Criteria to determine NAION diagnosis in medical record**

| **DECISION** | **CRITERIA** |
| --- | --- |
| **Highly likely NAION** | Select if all three of the following criteria are met: |
|  | - Note from an optometrist, ophthalmologist or neurologist (MD or DO) indicating patient has ION - Automated visual field defect consistent with ION, i.e. altitudinal defect especially inferior - Observation or documentation of optic nerve head edema in one eye if patient evaluated within 30 days of visual loss |
|  | AND  1 or more of the following confirmatory findings: |
|  | - Finding of a relative afferent pupillary defect with no evidence of pallor in contralateral optic nerve on exam - Optical coherence tomography (OCT) showing thickening of the retinal nerve fiber layer in the acute phase (≤30 days after vision loss) - OCT showing thinning of the retinal ganglion cell layer or complex >30 days after visual loss in the affected eye |
| **Likely NAION** | Select if all of the following criteria are met: |
|  | Note from an optometrist, ophthalmologist or neurologist (MD or DO) indicating patient has ION |
|  | AND  1 or more of the following confirmatory findings: |
|  | - Observation or documentation of optic nerve head edema in the affected eye if patient is evaluated within 30 days of visual loss - Optic nerve head pallor (possibly with residual edema) in newly involved eye if patient evaluated >30 days after vision loss - OCT thinning of the retinal ganglion cell layer or complex >30 days after vision loss in the affected eye - Automated visual field defect consistent with ION |
| **Event date relative to the claims data index date** | The claims data algorithm provides an index date of the event of interest. Please indicate any discrepancies of more than 1 week between the claims-based index date and the clinical event date. |
| **Unlikely NAION** | Select if all of the following criteria are met: |
|  | Note from a clinician indicating the patient has ION AND no confirmatory finding on ophthalmologic exam or OCT |
| **Insufficient information** | Select if there is no note indicating ION diagnosis |

**Appendix Table 4: Select annotator comments illustrating the limitations to make final determination for the patients with “some” clinical information in HealthVerity data**

| **Annotator comments** | **Documentation limitation** |
| --- | --- |
| “NAION mentioned only as a diagnostic code, without additional supporting information.” | Diagnosis referenced without supporting clinical detail |
| “ION is mentioned in the record, but all clinical notes focus on proliferative diabetic retinopathy, with no discussion of ischemic optic neuropathy.” | Diagnosis mentioned but notes focus on alternative pathology |
| “Not enough clinical information beyond a note stating possible ischemic optic neuropathy; no examination findings or imaging were documented.”  “There is no evidence in the notes to support an ischemic event involving the optic nerve.” | Lack of notes with objective findings from ophthalmology exam, imaging, etc. which were available during prior MGB validation study |
| “ION appears to be inferred from a claims date, with no documented index date or clinician type.” | Reliance on diagnosis from claims data since no information in notes. |
| “The term ‘ischemic optic atrophy’ is used without clinical correlation.”  “The note describes the diagnosis as ‘probably NAION,’ without further supporting detail.” | Ambiguous use of terminology |
